# Reproducibility of Postoperative Respiratory Failure Prediction Models Across Electronic Health Record and Common Data Model Representations: Implications for Critical Care

**DOI:** 10.64898/2026.12.11.26370280

**Authors:** Jacqueline C. Stocking, Sili Fan, Garth H. Utter, Theodora Wingert, Kelly Feldman, J. Matthew Aldrich, Michael K. Ong, Alpesh N. Amin, Laura Haines, Maxime Cannesson, Michael A. Gropper, Christian E. Sandrock, Nicholas J. Kenyon, Timothy E. Albertson

## Abstract

**Objective:** To evaluate whether independently fitted postoperative respiratory failure (PRF) prediction models using native EHR and common data model representations preserve patient-level risk prioritization and generate comparable hypothetical ICU-related clinical alert workloads for early identification of patients at risk for prolonged mechanical ventilation in the ICU.

**Design:** Retrospective, single-center paired comparison of independently fitted prediction models.

**Setting:** Academic tertiary and quaternary care medical center.

**Patients:** Adults undergoing elective surgery with general anesthesia between October 2015 and September 2025; 31,439 surgical encounters were common to both data representations.

**Interventions:** None.

**Measurements and Main Results:** PRF was defined as invasive mechanical ventilation exceeding 48 cumulative hours after anesthesia handoff, a complication primarily managed in the ICU. Separate LASSO-penalized logistic regression models were developed using harmonized predictors available from the Epic EHR at anesthesia handoff and the Observational Medical Outcomes Partnership (OMOP) common data model. Optimism-corrected AUROCs were 0.850 (Epic) and 0.852 (OMOP), with a paired difference of +0.0027 (95% bootstrap interval, −0.0006 to +0.0161). At a fixed 10% hypothetical alert rate, each model flagged the 3,144 encounters with the highest predicted risk; 2,917 (92.8%; 95% CI, 92.2%–93.7%) were shared between models, while 454 appeared on only one list. Of 173 PRF cases flagged by either model, 165 (95.4%) were identified by both models. In repeated patient-grouped cross-validation, achieving 90% sensitivity required flagging 52.1% of Epic and 49.3% of OMOP encounters, corresponding to 68 and 65 evaluations per PRF case detected.

**Conclusions:** Epic- and OMOP-derived models showed similar discrimination and substantial agreement in identifying patients at risk for prolonged postoperative ventilation. However, differences in risk prioritization persisted, and high-sensitivity screening required evaluating approximately half of surgical encounters. These findings underscore the importance of data fidelity, patient-level agreement, and alert burden when considering prediction models for ICU risk assessment and postoperative critical care planning.

**KEY POINTS:** *Question:* Do native EHR and common data model representations identify the same surgical encounters at high risk for postoperative respiratory failure in the ICU?

*Findings:* In this paired prediction-model study of 31,439 surgical encounters, 92.8% of the models’ top-decile alert lists overlapped. Achieving 90% sensitivity required flagging approximately half of encounters in cross-validation.

*Meaning:* Reliable data reconstruction alone is insufficient for bedside implementation of risk prediction; clinicians must also consider which patients are prioritized and the workload that will be generated by proposed alert thresholds.

## INTRODUCTION

Risk scores, early warning systems, and electronic health record (EHR)-based prediction tools are increasingly used in critical care. Their clinical value depends not only on discrimination but also on the reliability of clinical inputs, reproducibility of risk prioritization, and workload generated by proposed alert thresholds. Differences in locally defined EHR data may alter high-risk patient identification across systems, making external validation essential before applying a model at another institution.[1, 2]

Multicenter EHR research is challenged by differences in documentation, coding, and data representation. Common data models, including the Observational Medical Outcomes Partnership (OMOP) common data model, facilitate research across heterogeneous databases through standardized data structures, vocabularies, and analytic approaches.[3, 4] However, standardization does not necessarily preserve clinical meaning or ensure reproducible EHR-derived phenotypes. Prior studies have identified incomplete medication mappings, variable agreement between phenotype implementations, and barriers related to local data representation and implementation.[5, 6]

These challenges are particularly important in critical care, where complex clinical exposures require reconstruction beyond vocabulary matching. An evaluation of 226 concepts from the Society of Critical Care Medicine’s Critical Care Data Dictionary found that only 49.6% had direct OMOP equivalents, while the remainder required modification or lacked suitable mappings.[7] In our prior Epic-to-OMOP mapping study, only 40.7% of 538 source concepts had exact vocabulary matches, whereas clinical-representation concordance reached 97.4%, and analysis-ready variable concordance exceeded 99% after reconstruction.[8] A two-institution study of postoperative healthcare-associated infections found that restricting EHR features to standardized vocabulary concepts reduced the decline in predictive performance during external validation.[9] Whether high-fidelity reconstruction of clinical variables preserves prediction-model performance and identifies the same patients as high risk remains uncertain. Postoperative respiratory failure (PRF) provides a well-defined and clinically important setting in which to examine this question.

PRF, defined in this study as invasive mechanical ventilation exceeding 48 cumulative hours after anesthesia handoff, is associated with increased morbidity and mortality as well as prolonged ICU and hospital stays.[10-12] Our previously published Epic-derived prediction model estimated PRF risk at anesthesia handoff and achieved an optimism-corrected AUROC of 0.835. Among patients who developed PRF in that cohort, 98.7% received ICU care, highlighting its relevance to early postoperative critical care risk assessment.[13] Because PRF is uncommon, multicenter evaluation is important, but implementation also requires reliable clinical data representation and assessment of potential alert workload.

As an intermediate step toward multicenter evaluation, we independently developed PRF prediction models using Epic and OMOP representations of the same surgical encounters. We compared discrimination, calibration, encounter-level risk agreement, and hypothetical alert burden, emphasizing whether the models identified the same high-risk surgical encounters at equivalent alert rates. The aim of this paired, single-center study was to evaluate the reproducibility of model performance and encounter-level predictions across Epic and OMOP data representations.

## MATERIALS AND METHODS

### Design and population

We conducted a retrospective paired EHR-representation study at UC Davis Medical Center, a 660-bed academic tertiary and quaternary care hospital in Sacramento, California. Eligible encounters included consecutive elective inpatient surgical procedures performed under general anesthesia in an operating suite in adults aged 18 years or older from October 1, 2015, through September 30, 2025, with discharge by December 31, 2025. Encounters involving patients with a tracheostomy present on admission were excluded. The UC Davis Institutional Review Board determined that the study posed minimal risk and granted a waiver of consent and HIPAA authorization. The study was reported in accordance with applicable TRIPOD+AI guidelines.[14] All analyses were performed in R version 4.4.2 (R Foundation for Statistical Computing, Vienna, Austria) using the glmnet (version 4.1.10), mice (version 3.19.0), and pROC (version 1.18.5) packages.

### Outcome, predictors, and pairing

PRF was defined as invasive mechanical ventilation exceeding 48 cumulative hours after anesthesia handoff. Epic and OMOP extracts were independently assembled and matched using de-identified surgical encounter identifiers, allowing direct comparison of the same encounters and outcome classifications (Figure 1). The same 15 candidate predictors identified in our previous predictive model[13] were specified for both models, encompassing demographics, surgical characteristics, perioperative physiology, respiratory measurements, vasopressor exposure, and fluid balance (eTable 1). Complex predictors were reconstructed using prespecified clinical definitions and temporal rules, as detailed in our vocabulary mapping study.[8] Elixhauser comorbidity information was unavailable in the paired OMOP predictor set and was therefore evaluated only in an Epic-specific sensitivity analysis.

**Figure 1.**
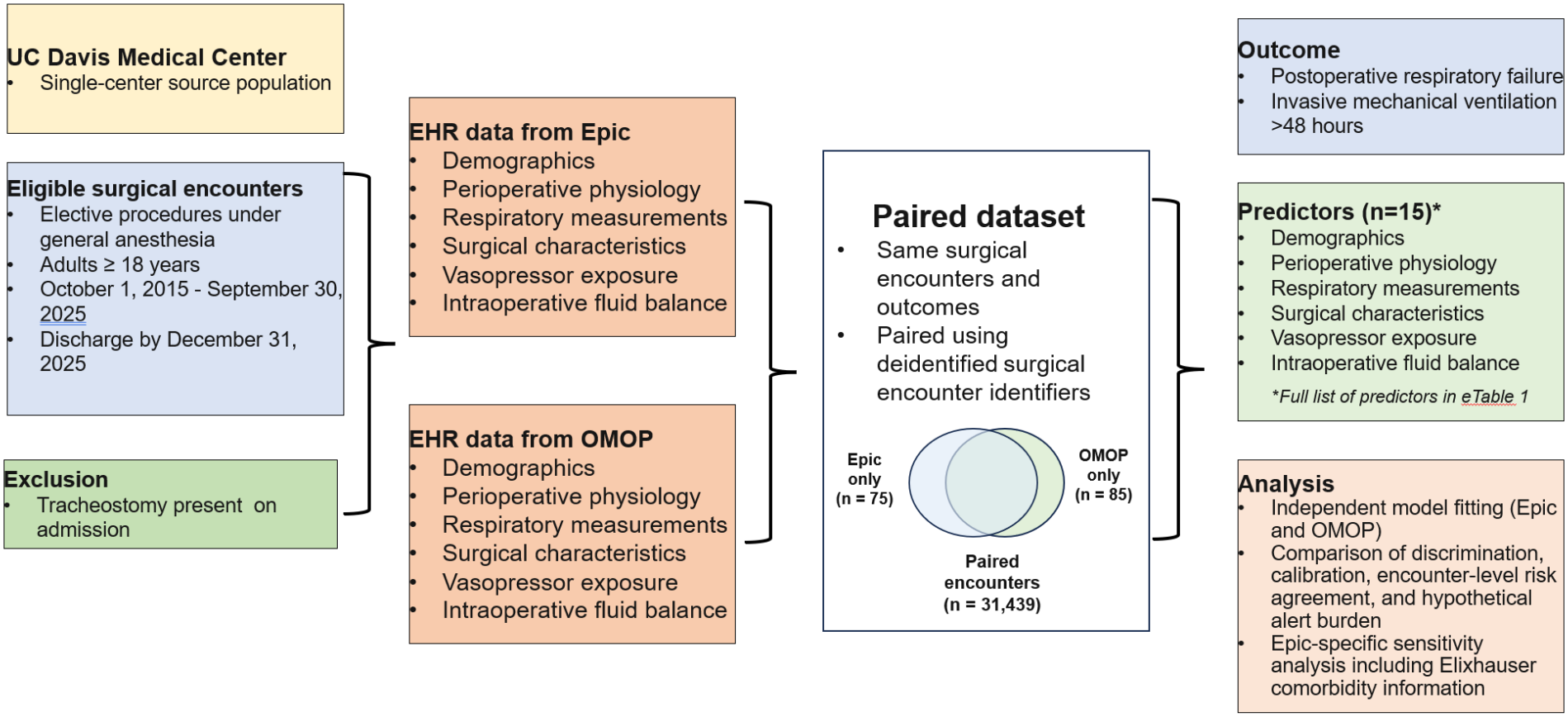
Study Design and Paired Comparison of Epic- and OMOP-Derived Prediction Models. Eligible encounters included elective surgical procedures performed under general anesthesia in adults aged 18 years or older from October 1, 2015, through September 30, 2025, with discharge by December 31, 2025; encounters with tracheostomy present on admission were excluded. Native Epic (31,514 encounters) and OMOP common data model (31,524 encounters) data were independently extracted, and 15 candidate predictors were constructed using harmonized clinical definitions and temporal rules (eTable 1). The datasets included 31,439 matched surgical encounters, with 75 unique to Epic and 85 unique to OMOP. Postoperative respiratory failure was defined as invasive mechanical ventilation exceeding 48 cumulative hours after anesthesia handoff, with identical outcome classifications among matched encounters. Separate LASSO-penalized logistic regression models were fitted to each representation to compare discrimination, calibration, encounter-level risk prioritization, and hypothetical alert burden. Elixhauser comorbidity information was evaluated separately in an Epic-only sensitivity analysis. This single-institution study assessed cross-representation reproducibility rather than external validation or transfer of fixed model coefficients between systems.

### Model development and internal validation

Separate least absolute shrinkage and selection operator (LASSO)-penalized logistic regression models were fitted to Epic and OMOP data using the same candidate predictors, coding rules, and reference categories (eTable 1). Primary analyses used models fitted to the paired cohort, with models fitted to each full-source cohort included for comparison. Patient-grouped 10-fold cross-validation selected the regularization penalty according to the one-standard-error rule. Missing predictor values were imputed using a single stochastic chained-equations completion per model fit, rather than Rubin-pooled multiple imputation. Internal validation and optimism correction used 250 paired patient-cluster bootstrap resamples, whereas a separate 2,000-resample paired patient-cluster bootstrap estimated uncertainty in the OMOP-minus-Epic area under the receiver operating characteristic curve (AUROC) contrast. Imputation was repeated within outer resampling procedures but was not nested within every inner penalty-selection fold.[15, 16] Additional methods are in Supplemental Appendix 1 (Sections 1.1 - 1.2).

### Performance and hypothetical operating points

We evaluated model discrimination using the AUROC and area under the precision–recall curve (AUPRC), along with calibration and the Brier score. Optimism-corrected performance estimates and apparent development-sample performance were evaluated. At prespecified hypothetical alert rates, each paired-cohort model flagged its highest-risk encounters using a source-specific threshold. Alert-list overlap, risk-ranking correlation, and agreement were evaluated among encounters common to both representations. Patient-cluster bootstrap confidence intervals for alert-list overlap were estimated by resampling patients and recalculating thresholds while holding the fitted models fixed. To assess stochastic fitting variability, each source-specific model was refitted 10 times using different seeds, and median top-decile alert-list overlap was compared within and between data sources (Supplemental Appendix 1, Sections 1.3 - 1.4).

To obtain out-of-fold estimates of operating characteristics, we conducted five repeats of 10-fold patient-grouped cross-validation, with imputation and model selection repeated within each training fold. The number needed to evaluate (NNE) was calculated as the number of flagged encounters divided by the number of PRF cases detected (Supplemental Appendix 1, Section 1.5). Apparent development-sample operating characteristics were evaluated separately. All alert thresholds were hypothetical and were not prospectively deployed. No equivalence margin was prespecified. Additional statistical methods and interpretation details are provided in Supplemental Appendix, Sections 1.6 – 1.8.

## RESULTS

### Cohort and predictor selection

Epic included 31,514 surgical encounters (266 PRF events), and OMOP included 31,524 encounters (265 PRF events). The paired analysis included 31,439 encounters from 27,078 patients, including 265 PRF events (0.84%); outcome classifications agreed for all matched encounters. Although some patients contributed to multiple surgical encounters, no patient experienced more than one PRF event. Seventy-five encounters appeared only in Epic and 85 only in OMOP (Table 1). Surgical specialty classification agreed in 94.2% of paired encounters (κ ≈ 0.93), whereas most other analytic inputs demonstrated higher concordance (eTable 2; eFigure 1).

**Table 1.** Cohort characteristics and representation agreement. Epic and OMOP (Observational Medical Outcomes Partnership) represent independently extracted electronic health record datasets from the same institution. The paired cohort includes 31,439 surgical encounters identified in both datasets, with **75** encounters unique to Epic and **85** unique to OMOP. Postoperative respiratory failure (PRF) was defined as invasive mechanical ventilation exceeding 48 cumulative hours after anesthesia handoff. PRF outcome classification was identical across all paired encounters (100% agreement). Prevalence percentages are rounded to two decimal places. A dash (—) indicates not applicable.

| **Measure** | **Epic** | **OMOP** | **Paired** |
|---|---|---|---|
| Eligible encounters | 31,514 | 31,524 | 31,439 |
| PRF events | 266 | 265 | 265 |
| PRF prevalence | 0.84% | 0.84% | 0.84% |
| Source-only encounters | 75 | 85 | — |
| Paired outcome agreement | — | — | 100% |

Both models were developed using the same 15 candidate predictors. The paired-cohort Epic and OMOP models, which produced the estimates below, retained 17 and 14 encoded terms, respectively, representing 14 and 13 clinical variables; all 14 OMOP terms were also retained in the Epic model (eTable 3). Retained-term counts varied across model fits; models fitted to each full source cohort retained 14 Epic and 10 OMOP encoded terms (eTables 4 and 5).

### Discrimination and calibration

Optimism-corrected AUROC was 0.850 for Epic and 0.852 for OMOP. The separately estimated paired OMOP-minus-Epic AUROC contrast was +0.0027 (95% bootstrap interval, −0.0006 to +0.0161). Optimism-corrected AUPRC was 0.138 for Epic and 0.142 for OMOP, with observed-to-expected ratios of 1.007 in both models (Table 2). The corresponding apparent development-sample curves are shown in eFigures 2-4.

**Table 2.**
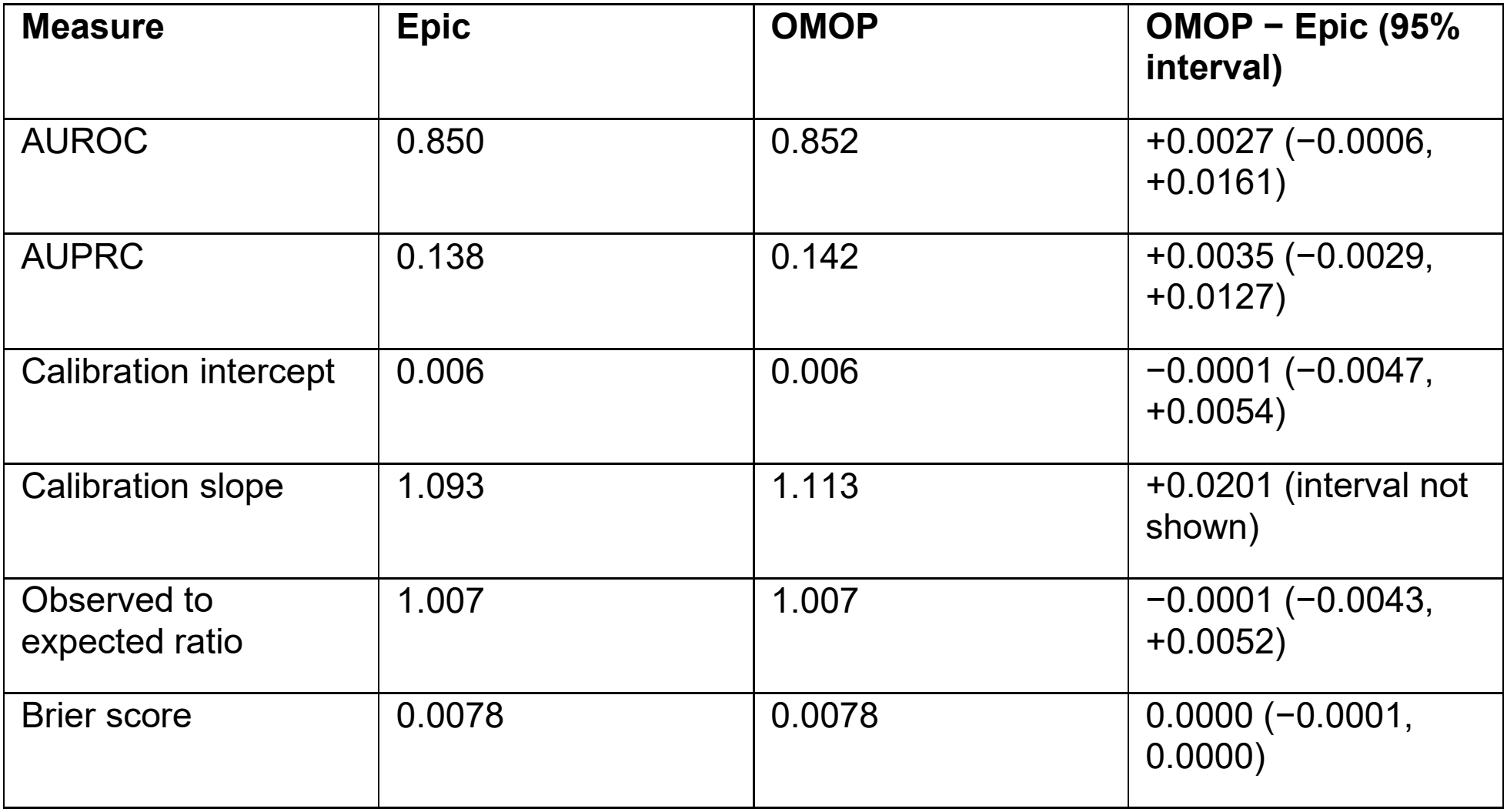
Prediction model performance. AUROC indicates area under the receiver operating characteristic curve; AUPRC, area under the precision–recall curve. All estimates are optimism-corrected (250 paired patient-cluster bootstrap resamples) for the models fitted to the 31,439 paired encounters. The AUROC contrast and its interval come from a separate 2,000-resample paired bootstrap and were computed from unrounded estimates, so they differ slightly from the difference of the displayed values. Intervals are 95% location-shifted patient-cluster bootstrap intervals; for the calibration slope this interval was strongly off-center (for Epic it did not contain the point estimate), so none is shown. Apparent receiver operating characteristic, precision–recall, and calibration curves are presented in eFigures 2 - 4. Detailed estimation and resampling procedures are described in Supplemental Appendix 1.

| **Measure** | **Epic** | **OMOP** | **OMOP − Epic (95% interval)** |
|---|---|---|---|
| AUROC | 0.850 | 0.852 | +0.0027 (−0.0006, +0.0161) |
| AUPRC | 0.138 | 0.142 | +0.0035 (−0.0029, +0.0127) |
| Calibration intercept | 0.006 | 0.006 | −0.0001 (−0.0047, +0.0054) |
| Calibration slope | 1.093 | 1.113 | +0.0201 (interval not shown) |
| Observed to expected ratio | 1.007 | 1.007 | −0.0001 (−0.0043, +0.0052) |
| Brier score | 0.0078 | 0.0078 | 0.0000 (−0.0001, 0.0000) |

### Clinical operating characteristics

At a fixed 10% hypothetical alert rate, each independently fitted model flagged the 3,144 encounters with the highest predicted PRF risk among the 31,439 paired encounters. Of these, 2,917 were flagged by both models (92.8% of each list; 95% CI, 92.2%–93.7%; Cohen’s κ = 0.92), while 227 were flagged by Epic alone and 227 by OMOP alone (eTable 6). Alert-list overlap ranged from 91.9% to 93.1% across alert rates of 1%–30%. Among 173 PRF cases flagged by either model, 165 (95.4%) were identified by both (eTable 6).

Although 454 encounters were flagged by only one model, 94.3% remained at or above the other model’s 80th predicted-risk percentile, indicating that most discordant encounters were still ranked relatively highly by both models (eTable 6). Overall predicted-risk rankings were strongly correlated (Spearman ρ = 0.972). Same-source model refits demonstrated greater median top-decile alert-list overlap than cross-source refits (98.3% vs 93.8%) (eTable 6).

Apparent development-sample operating characteristics were similar between models (eTable 7). At a fixed 10% alert rate, sensitivity was 63% for Epic and 65% for OMOP, with corresponding positive predictive values of 5.3% and 5.4%, respectively (eFigure 5A). These estimates reflect apparent rather than internally validated performance.

In repeated patient-grouped cross-validation, sensitivity at a fixed 10% alert rate was approximately 61% for Epic and 62% for OMOP, corresponding to an NNE of approximately 19. Achieving 90% sensitivity required flagging 52.1% of Epic encounters and 49.3% of OMOP encounters, with corresponding specificities of 48.3% and 51.1% and NNE values of 68 and 65, respectively (Table 3; eTable 8). Identifying 90% of PRF cases would require evaluating approximately half of all surgical encounters under these hypothetical screening thresholds. These *out-of-fold* workload estimates were less favorable than the *apparent* development-sample estimates (eTables 7 and 8, eFigure 5B).

**Table 3.** Cross-Validated Alert Burden and Yield at Prespecified Operating Targets. Values are from five repeats of 10-fold patient-grouped cross-validation. NNE indicates number needed to evaluate, calculated as flagged encounters divided by PRF cases detected. All operating points represent hypothetical thresholds; no alerts were prospectively deployed.

| **Target** | **Epic** | **OMOP** | **Clinical Interpretation** |
|---|---|---|---|
| 10% alert rate | ~61% sensitivity, NNE ~19 | ~62% sensitivity, NNE ~19 | Approximately 19 encounters evaluated per PRF case detected |
| 90% sensitivity | 52.1% flagged; 48.3% specificity, NNE 68 | 49.3% flagged; 51.1% specificity, NNE 65 | NNE: 68 (Epic), 65 (OMOP) |

### Sensitivity analyses

Surgical-specialty classification agreed for 94.2% of paired encounters (κ = 0.93). All 1,823 discordant classifications arose from two systematic source-mapping differences. Epic classified 1,480 orthopedic/spine encounters as neurosurgery/spine, whereas OMOP classified them as orthopedics; Epic classified 343 encounters in the combined acute care surgery/pulmonary group as cardiovascular/cardiothoracic, whereas OMOP classified them as general surgery (eTable 2; eFigure 1). Among encounters flagged by only one model, 33.9% had discordant surgical-specialty classifications, compared with 3.1% of encounters flagged by both models (eTable 9).

PRF prevalence was lower among encounters with discordant than concordant specialty classifications (0.27% vs 0.88%; concordant-minus-discordant difference, approximately 0.60 percentage points; patient-cluster bootstrap 95% interval, 0.31 - 0.85 percentage points). Using the same 250 paired bootstrap resamples as the primary analysis, aligning OMOP specialty classifications to the Epic reference changed the OMOP-minus-Epic AUROC contrast from +0.0027 to −0.0015 (eTable 10). Additional sensitivity analyses examined imputation procedures and the contribution of Elixhauser comorbidity information in the Epic cohort (eTable 10).

## DISCUSSION

For bedside surgery and ICU clinicians using predictive models, the critical question is not only whether models developed using different EHR representations achieve similar AUROCs, but whether they identify the same surgical encounters as higher risk. At a hypothetical 10% alert rate, 92.8% of each model’s flagged encounters were shared, while 454 encounters appeared on only one model’s list (Figure 2). Among these discordant encounters, 94.3% remained at or above the other model’s 80th predicted-risk percentile (eTable 6). Thus, despite similar aggregate performance, differences in data representation and model fitting may alter patient-level prioritization. High concordance does not establish clinical interchangeability or benefit.

**Figure 2.**
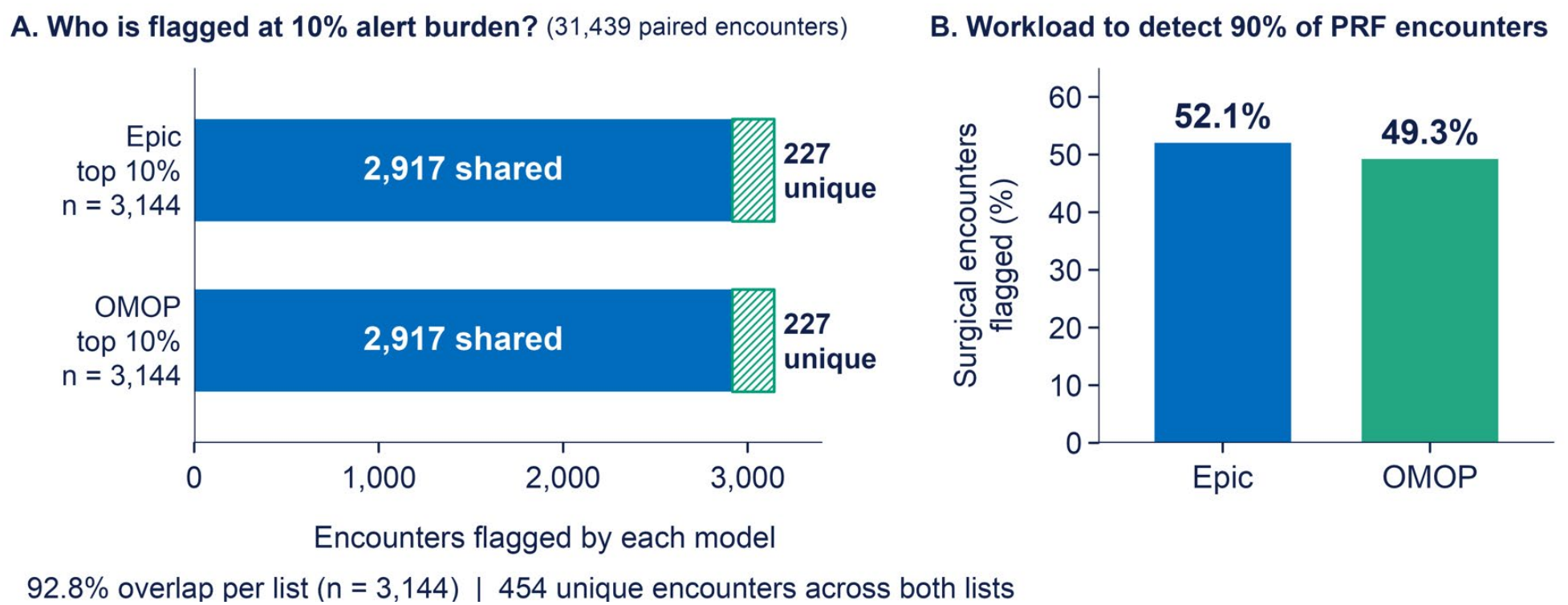
Encounter-Level Agreement and Hypothetical Clinical Workload. Panel A illustrates apparent alert-list agreement between independently fitted Epic and OMOP models at a fixed 10% hypothetical alert rate. Each model flagged 3,144 of 31,439 paired surgical encounters, with 2,917 shared (92.8% of each list) and 227 unique to each model (eTable 6). Panel B shows the proportion of surgical encounters requiring evaluation to achieve 90% sensitivity in five repeats of 10-fold patient-grouped cross-validation: 52.1% for Epic and 49.3% for OMOP (Table 3; eTable 8). Panel A represents descriptive development-sample agreement, whereas Panel B presents out-of-fold operating characteristics. Neither model was prospectively deployed, and these hypothetical thresholds do not establish clinical effectiveness.

The choice between native EHR and common data model implementations also involves practical considerations. Epic-based models may integrate more readily into existing clinical workflows, whereas OMOP may facilitate standardized multicenter evaluation but requires data transformation, analytic variable reconstruction, and validation against source records. These potential differences in implementation complexity, personnel requirements, and cost were not evaluated but are relevant to clinical scalability.

Our intended decision point is anesthesia handoff, before the postoperative ventilation course defining PRF has elapsed. For patients transferred to an ICU, risk estimates could support handoff communication, enhanced surveillance, and individualized assessment of ventilator settings, fluid balance, and hemodynamic support. Our prior multicenter study identified higher intraoperative ventilator pressure and volume exposures and greater positive fluid balance during the first 24 postoperative hours as possibly modifiable factors associated with PRF occurring in the first five postoperative days.[10] However, neither our prior association study nor the present prediction study establishes that modifying predictor variable exposures prevents PRF; prospective evaluation of model-guided interventions is required.

Beyond individual patient risk assessment, aggregated risk estimates at anesthesia handoff could potentially help anticipate prolonged postoperative ventilation and associated critical care resource needs, although their utility for ICU capacity planning remains unvalidated.

A clinically important finding is the workload required to achieve high sensitivity. Because PRF is relatively rare but potentially consequential, prioritizing sensitivity over specificity may be justified to minimize missed high-risk patients. However, detecting 90% of PRF cases required flagging 49% - 52% of surgical encounters, corresponding to 65 - 68 hypothetical clinical evaluations per PRF case detected. Such workloads may be impractical for interruptive bedside alerts, particularly in ICUs where multiple predictive tools compete for clinician attention. Selective risk communication or population-level planning may represent more feasible applications, depending on the clinical actions triggered and available resources. Clinical utility may also be limited by the heterogeneity of PRF, as different pathways to respiratory failure may require different preventive interventions. Identifying patients at high risk does not necessarily identify the underlying mechanism, and subsequent clinical management may modify that risk. Future investigation of PRF phenotypes and additional surgical and patient characteristics may inform more targeted risk assessment and intervention strategies. Apparent development-sample operating characteristics were more favorable than repeated out-of-fold estimates, emphasizing the importance of internal validation.[1] External validation and clinical utility assessment remain necessary before implementation.[2]

Standardizing EHR terminology does not necessarily preserve the clinical meaning of predictors used in critical care models. Of 226 concepts evaluated from the Society of Critical Care Medicine’s Critical Care Data Dictionary, only 49.6% had direct OMOP equivalents, while 46.4% required modification, and 4.0% lacked suitable mappings. Challenges were particularly evident for ventilator parameters, temporal specifications, and advanced organ-support concepts.[7] Other SCCM-sponsored work has emphasized the importance of data quality, harmonization, and interoperability for multicenter critical care research.[17] Similarly, our reconstruction of ventilation duration and continuous vasopressor exposure required temporal and clinical logic beyond vocabulary matching.[8] Surgical-specialty classification also differed between Epic and OMOP, resulting in 1,823 discordant encounter classifications (eTable 2; eFigure 1). Aligning surgical-specialty classifications across representations altered the observed AUROC contrast, suggesting that model performance was sensitive to these classification differences. However, this analysis does not establish a causal effect or determine which classification is clinically correct.

Prior studies demonstrate that standardized data structures do not ensure equivalent clinical representations. In a six-database study, transformation to OMOP achieved high vocabulary-mapping rates but excluded some patients and observations because of source-data quality issues.[4] A multicenter phenotype-portability study found agreement ranging from 43% to 100% between OMOP-based and previously implemented phenotypes at sites able to perform the comparison.[6] Our study extends this evidence to encounter-level risk prioritization. Despite greater than 99% concordance of reconstructed analytic variables in our prior mapping study,[8] independently fitted Epic and OMOP models assigned some surgical encounters to different high-risk groups. Similarly, external validation of an ICU mortality prediction model across 39 hospitals demonstrated variation in discrimination (AUROC, 0.73–0.81) despite EHR harmonization.[18] Together, these findings underscore the need to evaluate clinical data fidelity, encounter-level agreement, calibration, and alert workload before multicenter implementation. More broadly, clinically informed reconstruction within OMOP may facilitate multicenter investigation of uncommon postoperative complications by preserving granular clinical information needed to examine risk factors, identify potentially modifiable exposures, and compare outcomes across institutions. This approach could also provide a foundation for future multicenter studies evaluating interventions to reduce postoperative complications.

Several limitations temper interpretation. This single-center study compared two representations of shared records rather than externally validating a model at another institution. Models were independently fitted rather than transferred with fixed coefficients, so differences in encounter-level risk prioritization may reflect data representation, differences in estimated coefficients, or stochastic model-fitting variability. Alert-list overlap was apparent and descriptive, with bootstrap intervals conditional on fitted models; repeated out-of-fold operating characteristics used a separate validation procedure. The PRF outcome was rare and did not explicitly account for death before the 48-hour outcome threshold. Primary modeling used one stochastic imputation per fit rather than Rubin-pooled multiple imputation, and imputation was not nested within each inner tuning fold. Some historical eligibility exclusions could not be reconstructed from corrected extracts. No equivalence margin was specified, and prospective alert workflows or clinical outcomes of model-guided care were not evaluated. Because PRF was defined by prolonged postoperative mechanical ventilation, institutional variation in ventilation and extubation practices may also affect model transportability and utility for ICU resource planning.

The next step is external validation of a locked model at independent institutions, using predictors available at anesthesia handoff. Evaluation should include predictor reconstruction, calibration, prespecified alert thresholds, and decision-analytic assessment of potential clinical benefit.[1, 2, 19, 20] Future studies should also examine implementation resources, workflow integration, and potential applications to ICU capacity planning. Prospective evaluation is needed to determine whether model-guided care improves outcomes without excessive clinical workload. Before implementing EHR-based prediction models across institutions, preserving patient-level risk prioritization across data representations is an essential intermediate step.

## CONCLUSIONS

Independently fitted Epic- and OMOP-derived PRF models demonstrated similar discrimination and substantial agreement in identifying high-risk surgical encounters in this single-center study. Nevertheless, at a fixed 10% alert rate targeting the highest-risk encounters, 454 were flagged by only one model, while achieving 90% sensitivity required flagging approximately half of all surgical encounters in cross-validation. These findings underscore the importance of evaluating clinical data fidelity, encounter-level risk prioritization, and alert burden when extending EHR-based prediction models across institutions. For surgery and ICU clinicians, risk estimates available at anesthesia handoff may support targeted monitoring and assessment of potentially modifiable clinical factors, with possible applications to critical care resource planning. External validation and prospective studies are needed to determine whether such model-guided care improves outcomes without imposing an unacceptable clinical workload.

## Supporting information

Supplemental Matter

## Data Availability

All data produced in the present study are available upon reasonable request to the authors

## Author Contributions

Stocking: conceptualization, data curation, formal analysis, funding acquisition, investigation, methodology, validation, visualization, writing – original draft, writing – review and editing

Fan: formal analysis, methodology, validation, visualization, writing – original draft, writing – review and editing

Utter: conceptualization, methodology, writing – review and editing

Wingert: conceptualization, methodology, writing – review and editing

Feldman: conceptualization, methodology, writing – review and editing

Aldrich: conceptualization, methodology, writing – review and editing

Ong: conceptualization, methodology, writing – review and editing

Amin: conceptualization, methodology, writing – review and editing

Haines: conceptualization, methodology, writing – review and editing

Cannesson: conceptualization, methodology, writing – review and editing

Gropper: conceptualization, supervision, methodology, writing – review and editing

Sandrock: conceptualization, methodology, writing – review and editing

Kenyon: conceptualization, methodology, writing – review and editing

Albertson: conceptualization, methodology, writing – review and editing

## Acknowledgments

Orion Stewart, PhD, Anna Liu, Brian Paciotti, PhD, and Jason Y. Adams, MD, Enterprise Analytics and Data Services (EADS), UC Davis Health, Information Technology for their assistance with data curation and Epic-to-OMOP mappings.

