## Supplemental Matter for "Reproducibility of Postoperative Respiratory Failure Prediction Models Across Electronic Health Record and Common Data Model Representations: Implications for Critical Care"

#### TABLE OF CONTENTS



| Supplemental content | Page |
|---|---|
| eTable 1. Candidate Predictor Specification | 2 |
| Appendix 1. Statistical Methods and Interpretation Details | 4 |
| eTable 2. Surgical-Specialty Discordance | 8 |
| eFigure 1. Concordance and Systematic Differences in Surgical-Specialty Classification Between Epic and OMOP | 9 |
| eTable 3. Retained Predictor Terms | 10 |
| eTable 4. Model Specifications: Full-Source and Paired-Cohort Fits | 10 |
| eTable 5. Complete coefficients for the paired-cohort and full-source models | 11 |
| eFigure 2. Apparent Receiver Operating Characteristic Curves for Epic and OMOP Models | 14 |
| eFigure 3. Apparent Precision–Recall Curves for Epic and OMOP Models | 15 |
| eFigure 4. Apparent Calibration of Predicted PRF Risk | 16 |
| eTable 6. Encounter-Level Agreement Between Epic and OMOP Models at a Fixed 10% Hypothetical Alert Rate | 16 |
| eTable 7. Apparent Development-Sample Operating Characteristics at Common Targets | 18 |
| eFigure 5. Apparent Alert Burden and Yield at Common Operating Targets | 19 |
| eTable 8. Comparison of Apparent and Out-of-Fold Clinical Operating Characteristics | 19 |
| eTable 9. Discordance Among Top-Decile Alert Groups | 20 |
| eTable 10. Selected Sensitivity Analyses | 21 |

**eTable1. Candidate predictor specification**

| Predictor | Definition and measurement window | Unit or coding (reference category) | Missing, Epic / OMOP, n (%) |
|---|---|---|---|
| Age | Age at surgery | Years, in decade bins 18–19, 20–29 … ≥90 (reference 60–69) | 2 (<0.1%) / 0 |
| Sex | Recorded sex | Male; female (reference); other or unknown | 0 / 0 |
| Race | Recorded race | White (reference); Black or African American; Asian, Pacific Islander, American Indian or Alaska Native; other or multiracial; unknown | 0 / 0 |
| Ethnicity | Recorded ethnicity | Not Hispanic or Latino (reference); Hispanic or Latino; unknown | 0 / 0 |
| BMI | Latest recorded value before anesthesia start | $kg/m^2$: <18.5; 18.5–24.9; 25–29.9 (reference); 30–34.9; 35–39.9; ≥40 | 261 (0.8%) / 97 (0.3%) |
| Primary payor | Primary payor for the admission | Commercial or private; Medicare (reference); Medicaid/Medi-Cal; other or unknown | 0 / 0 |
| Surgical | Surgical service (Epic: | Cardiovascular/cardiothoracic; | 0 / 0 |

| Predictor | Definition and measurement window | Unit or coding (reference category) | Missing, Epic / OMOP, n (%) |
| --- | --- | --- | --- |
| specialty | operating service; OMOP: common data model service grouper), mapped to eight groups | orthopedics (non-spine); neurosurgery/spine; oncology; ENT/ophthalmology/dental; pain management; general surgery (reference); OB-GYN/urology | |
| ASA physical status | Preoperative ASA class | ASA I–II vs ASA III–V (reference) | 0 / 1 (<0.1%) |
| Continuous vasopressor infusion | Any vasopressor given by continuous infusion between anesthesia start and stop | Yes vs no (reference) | 0 / 0 |
| Anesthesia duration | Anesthesia start to anesthesia stop | Hours | 5 (<0.1%) / 5 (<0.1%) |
| OR net fluid balance | Total intake minus total output, excluding irrigant, between anesthesia start and stop | Liters | 3 (<0.1%) / 3 (<0.1%) |
| Median $FiO_2$ | Median recorded value between anesthesia start and stop | Percent | 126 (0.4%) / 124 (0.4%) |
| Median heart rate | Median recorded value between anesthesia start | Beats/min | 23 (0.1%) / 23 (0.1%) |

| Predictor | Definition and measurement window | Unit or coding (reference category) | Missing, Epic / OMOP, n (%) |
| --- | --- | --- | --- |
| | and stop | | |
| Median set tidal volume | Median recorded value between anesthesia start and stop | mL | 236 (0.7%) / 236 (0.7%) |
| Median end-tidal $CO_2$ | Median recorded value between anesthesia start and stop | mmHg | 206 (0.7%) / 207 (0.7%) |

eTable 1. All 15 predictors are recorded by anesthesia stop, which this study takes as operating-room departure. Surgical specialty was selected over procedure codes because the information is available at the time of surgery, whereas CPT and ICD-10-PCS procedure codes are often not available until discharge when billing codes are applied. Missing counts are for the full source cohorts (Epic 31,514; OMOP 31,524 encounters) and include values set to missing because they were outside plausible ranges: $FiO_2$ <21% or >100%, heart rate <1 beat/min, set tidal volume <100 mL, end-tidal $CO_2$ <10 mmHg, BMI <10 or >100 $kg/m^2$, OR fluid intake or output <0 or >100 L, and nonpositive anesthesia duration. Blank sex, race, ethnicity, and payor values were coded to the other or unknown category, and blank Epic operating-room fluid fields, which denote no recorded fluid, were coded as 0 L. Remaining missing values were imputed as described in Appendix 1.1.

### Appendix 1. Statistical methods and interpretation details

#### Appendix 1.1. Model development and imputation

Separate LASSO-penalized logistic regression models were developed using the Epic and OMOP representations, with the same candidate predictors, coding conventions, and reference categories. Categorical predictors were dummy-coded, and all predictors were standardized within glmnet; coefficients are reported on the original scale. Patient-grouped 10-fold cross-validation was used to select the regularization penalty by cross-validated AUROC with the one-standard-error rule. Missing predictor values were completed using one stochastic chained-equations imputation per model fit rather than Rubin-pooled multiple imputation.

**Imputation.** The imputation models used the candidate predictors, with OR fluid intake and output in place of net fluid balance, which was calculated afterward. The outcome was not included. Missing values were completed by chained equations (mice 3.19.0; one completed dataset, five iterations), using the package defaults: predictive mean matching for continuous predictors and logistic or polytomous regression for categorical predictors. In every fit or resample, the training data were completed first and the evaluation data were then completed with the saved training models, so evaluation encounters never contributed to imputation. Values outside plausible ranges were set to missing beforehand (eTable 1). Missing values affected 0.15% of modeling cells, in 2.46% of Epic and 1.94% of OMOP encounters.

**Order of operations.** Within every model fit, bootstrap resample, and cross-validation training fold: (1) impute the training data; (2) dummy-code categorical predictors with fixed reference categories; (3) select the penalty by patient-grouped 10-fold cross-validation maximizing AUROC, applying the one-standard-error rule; (4) fit the LASSO model at that penalty. Software: R 4.4.2 with glmnet 4.1.10, mice 3.19.0, and pROC 1.18.5. The analysis seed was 42 (20261009 for the alert-agreement and out-of-fold interval bootstraps) and each fit or resample used its own derived seed; in paired analyses both sources shared each patient draw and fold assignment.

#### Appendix 1.2. Internal validation and AUROC comparison

Internal validation and optimism correction used 250 paired patient-cluster bootstrap resamples. A separate 2,000-resample paired patient-cluster bootstrap was used to estimate uncertainty in the OMOP-minus-Epic AUROC contrast. These procedures address different questions and should not be treated as interchangeable. In both, every resample repeated the full pipeline (imputation, encoding, penalty selection and LASSO fit) for both sources on the same patient draw.

The paired AUROC contrast is optimism-corrected: it is the apparent OMOP-minus-Epic difference minus the mean bootstrap optimism of that difference (−0.0001), giving +0.0027. Intervals for these estimates and contrasts are 95% location-shifted bootstrap intervals (Noma et al., 2021): the 2.5th and 97.5th percentiles of the bootstrap distribution of the apparent estimate, shifted by the mean optimism. These intervals need not be centered on the point estimate. For the calibration slope, the bootstrap distribution was far enough off-center that the Epic interval (1.115–1.353) excluded its own estimate (1.093), so slope intervals are not reported. Monte Carlo standard errors of the 2,000-resample interval endpoints were below 0.0004.

##### Appendix 1.3. Encounter-level alert agreement

Alert-list agreement was evaluated with predictions from the paired-cohort models on the 31,439 encounters common to both representations. At each fixed hypothetical alert rate, the Epic and OMOP models independently selected the highest-ranked encounters according to their source-specific predicted risks. Overlap was calculated as the proportion of encounters flagged by one model that were also flagged by the other. Cohen's $\kappa$ and the Jaccard index provided complementary measures of agreement. Patient-cluster bootstrap confidence intervals were generated using 1,000 resamples, with fitted models held fixed and alert thresholds recalculated within each resample. These intervals describe uncertainty in the observed alert-list agreement conditional on the fitted models and do not incorporate uncertainty from repeating the full model-development process.

##### Appendix 1.4. Stochastic model refits

To evaluate run-to-run variability, each source-specific model was refitted 10 times using different random seeds on the paired encounters. Median overlap of the top-decile alert lists was compared within sources and across Epic and OMOP refits (45 refit pairs within each source; 90 Epic–OMOP pairs). These analyses provide descriptive context for stochastic fitting variability but do not isolate the causal effect of data representation.

#### Appendix 1.5. Repeated out-of-fold validation

Clinical operating characteristics were estimated using five repeats of 10-fold patient-grouped cross-validation. Imputation and model selection were repeated within the training folds, and predictions for held-out encounters were used to estimate sensitivity, specificity, positive predictive value, flagged proportion, and number needed to evaluate. The number needed to evaluate was calculated as the number of encounters flagged divided by the number of PRF cases detected. These out-of-fold estimates were reported separately from apparent development-sample operating characteristics.

Each repeat used a new patient-grouped fold split shared by both sources, and within each training fold the penalty was selected by an inner patient-grouped 10-fold cross-validation, so every encounter received one out-of-fold prediction per repeat. Within each repeat, thresholds were set on the pooled out-of-fold predictions: for a sensitivity target, the highest risk threshold at which sensitivity reached the target (for 90%, 239 of 265 cases, 90.2%); for an alert-rate target, the threshold that flagged that share of encounters. The resulting operating characteristics were averaged across the five repeats. Intervals came from 1,000 patient-cluster bootstrap resamples of the out-of-fold predictions, with thresholds re-derived in each resample; they reflect patient sampling but not refitting.

#### Appendix 1.6. Apparent versus cross-validated operating points

The top-decile alert overlap describes the paired-cohort models evaluated on their development encounters. Its patient-cluster bootstrap intervals hold coefficients fixed while resampling patients and rederiving thresholds. These intervals do not incorporate uncertainty from repeating the entire model development pipeline. Repeated patient-grouped cross-validation separately estimates out-of-fold sensitivity, specificity, flagged proportion, and number needed to evaluate. The two estimands must not be combined as though they came from one validation procedure.

##### Appendix 1.7. Discordance and model refits

Ten random-seed refits per source provide a reference for run-to-run variability; they are not external validation. Surgical-specialty differences were enriched among discordant top-decile alerts, but 60.6% of discordant encounters had identical recorded inputs, leaving fitted coefficients and stochastic imputation as possible explanations. Neither source mapping nor specialty alignment was randomized; these analyses cannot establish a causal mechanism for individual alert changes.

##### Appendix 1.8. Reporting clarifications

The paired-cohort models used for the primary paired-cohort comparisons retained 17 Epic and 14 OMOP encoded terms; the full-source models retained 14 and 10. Coefficient lists from these distinct fits should not be conflated.

**eTable 2. Surgical-specialty discordance**

| Epic bin → OMOP bin | Encounters | Share of mismatches |
| --- | --- | --- |
| Neurosurgery/spine → Orthopedics | 1,480 | 81.2% |
| Cardiovascular/cardiothoracic → General surgery | 343 | 18.8% |
| **Total** | 1,823 | 100% |

eTable 2. Surgical-specialty classification agreed in 29,616 of 31,439 paired encounters (94.2%; Cohen's $\kappa = 0.93$). All 1,823 discordant classifications resulted from the two systematic mappings shown. Epic specialty was derived from the operating service, whereas OMOP specialty was derived from the common data model service grouper. Both were mapped to a common eight-category classification using source-specific crosswalks. Epic classifications

were used as the reference in the specialty-alignment sensitivity analysis; this choice does not independently establish clinical correctness.

**eFigure 1. Concordance and Systematic Differences in Surgical-Specialty Classification Between Epic and OMOP**

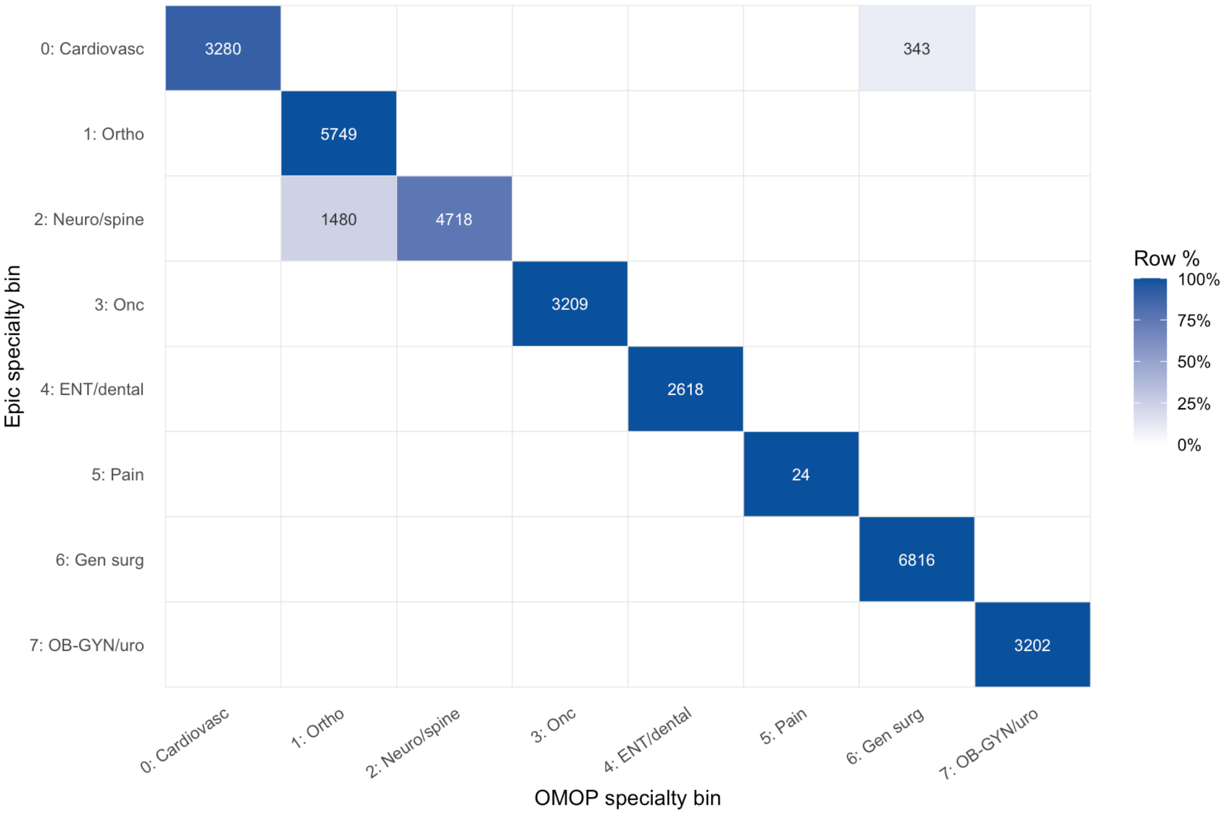


eFigure 1. Concordance and Systematic Differences in Surgical-Specialty Classification Between Epic and OMOP. Cell values represent encounter counts, and shading indicates the percentage within each Epic surgical-specialty category. Diagonal cells indicate concordant classifications; off-diagonal cells identify discordant mappings. Epic classified 1,480 Ortho Spine encounters as neurosurgery/spine, whereas OMOP classified them as orthopedics. Epic classified 343 encounters in the combined ACS/Pulmonary group as cardiovascular/cardiothoracic, whereas OMOP classified them as general surgery. These differences reflect source-specific classification rules and do not independently establish which category is clinically correct.

**eTable 3. Retained predictor terms**

| Comparison | Reported result |
| --- | --- |
| Epic retained terms | 17 |
| OMOP retained terms | 14 |
| Shared retained terms | 14 (all OMOP terms were also in Epic) |
| Additional Epic terms | BMI 18.5–24.9; BMI 30–34.9; median set tidal volume |
| Shared domains | Surgical specialty, race, ethnicity, age, BMI, ASA class, continuous vasopressor infusion, primary payor, anesthesia duration, OR fluid balance, median end-tidal $CO_2$, median $FiO_2$, median heart rate |

eTable 3**.** The paired-cohort Epic and OMOP models, which produced reported performance and agreement estimates, were developed using the same 15 candidate clinical predictors. Epic retained 17 encoded terms representing 14 clinical variables, whereas OMOP retained 14 encoded terms representing 13 clinical variables. All 14 OMOP retained terms were also present in the Epic model. Encoded terms may differ from the number of underlying clinical variables because categorical predictors can contribute to multiple model coefficients. Models fitted to each full-source cohort retained 14 Epic and 10 OMOP terms; coefficients for both fits are given in full (eTable 5).

**eTable 4. Model Specifications for Full-Source and Paired-Cohort Fits**

| Fit | Epic retained encoded terms | OMOP retained encoded terms |
| --- | --- | --- |

| | | |
|---|---|---|
| Full-source fits (each full source cohort) | 14 | 10 |
| Paired-cohort fits (31,439 paired encounters; used for primary paired-cohort comparisons) | 17 | 14 |

eTable 4. The paired-cohort models retained 17 Epic and 14 OMOP encoded terms, whereas models fitted to each full-source cohort retained 14 and 10. Out-of-fold operating characteristics were estimated separately using models refitted within each cross-validation training fold. These represent distinct model fits and should not be interpreted as inconsistent coefficient estimates from a single fitted model. Differences in retained terms may reflect changes in the analysis population and stochastic model fitting. Complete coefficient sets for both fits, with intercepts, predictor units, and reference categories, are listed in eTable 5.

**eTable 5. Complete coefficients for the paired-cohort and full-source models**

| Term | Paired-cohort Epic | Paired-cohort OMOP | Full-source Epic | Full-source OMOP |
|---|---|---|---|---|
| Intercept | −4.5890 | −4.3696 | −4.4384 | −4.4860 |
| Age 70–79 years (vs 60–69) | 0.0947 | 0.0907 | 0.0444 | — |
| Race unknown (vs White) | 0.5912 | 0.6505 | 0.5095 | 0.4016 |
| Ethnicity unknown (vs not Hispanic or Latino) | 0.1214 | 0.0064 | 0.0290 | — |
| BMI <18.5 $kg/m^2$ (vs 25–29.9) | 0.3112 | 0.2166 | 0.1035 | — |
| BMI 18.5–24.9 $kg/m^2$ (vs 25–29.9) | 0.0153 | — | — | — |

| Term | Paired-cohort Epic | Paired-cohort OMOP | Full-source Epic | Full-source OMOP |
|---|---|---|---|---|
| BMI 30–34.9 kg/m$^2$ (vs 25–29.9) | −0.0197 | — | — | — |
| Commercial or private payor (vs Medicare) | −0.3264 | −0.2893 | −0.2144 | −0.1579 |
| Cardiovascular/cardiothoracic surgery (vs general surgery) | 0.5433 | 0.5122 | 0.5680 | 0.5955 |
| Orthopedics, non-spine (vs general surgery) | −0.4829 | −0.7419 | −0.2854 | −0.4298 |
| ASA I–II (vs III–V) | −0.5339 | −0.4140 | −0.4047 | −0.2279 |
| Continuous vasopressor infusion (vs none) | 0.3549 | 0.3831 | 0.3492 | 0.3231 |
| Anesthesia duration, per hour | 0.2004 | 0.1964 | 0.1933 | 0.1910 |
| OR net fluid balance, per liter | 0.1282 | 0.1329 | 0.1313 | 0.1331 |
| Median $FiO_2$, per percentage point | 0.0111 | 0.0087 | 0.0090 | 0.0070 |
| Median heart rate, per beat/min | 0.0032 | 0.0014 | 0.0001 | — |
| Median set tidal volume, per mL | −0.0003 | — | — | — |
| Median end-tidal $CO_2$, per mmHg | −0.0766 | −0.0772 | −0.0738 | −0.0674 |

eTable 5. LASSO coefficients ($\beta$, log-odds scale) at the penalty chosen by the one-standard-error rule; — indicates a term not retained. Continuous predictors are per one unit of the stated measure; categorical terms are relative to the reference category in parentheses. All other encoded terms of the 15 candidate predictors were zero in all four models. Predicted risk = $1 / (1 + \exp[-(\text{intercept} + \Sigma\ \beta \times \text{value})])$. LASSO coefficients are shrunk toward zero and have no

standard errors; they describe predictive associations, not causal effects. Paired-cohort models: 31,439 common encounters, 265 PRF events. Full-source models: Epic 31,514 encounters, 266 events; OMOP 31,524 encounters, 265 events.

eFigures 2-4. The following figures display apparent discrimination and calibration for the paired-cohort models (31,439 encounters). They are presented to illustrate model behavior across predicted-risk thresholds and should not be interpreted as optimism-corrected or externally validated performance. Numerical internally validated performance estimates are reported in Table 2 of the main manuscript.

#### eFigure 2. Apparent Receiver Operating Characteristic Curves for Epic and OMOP Models

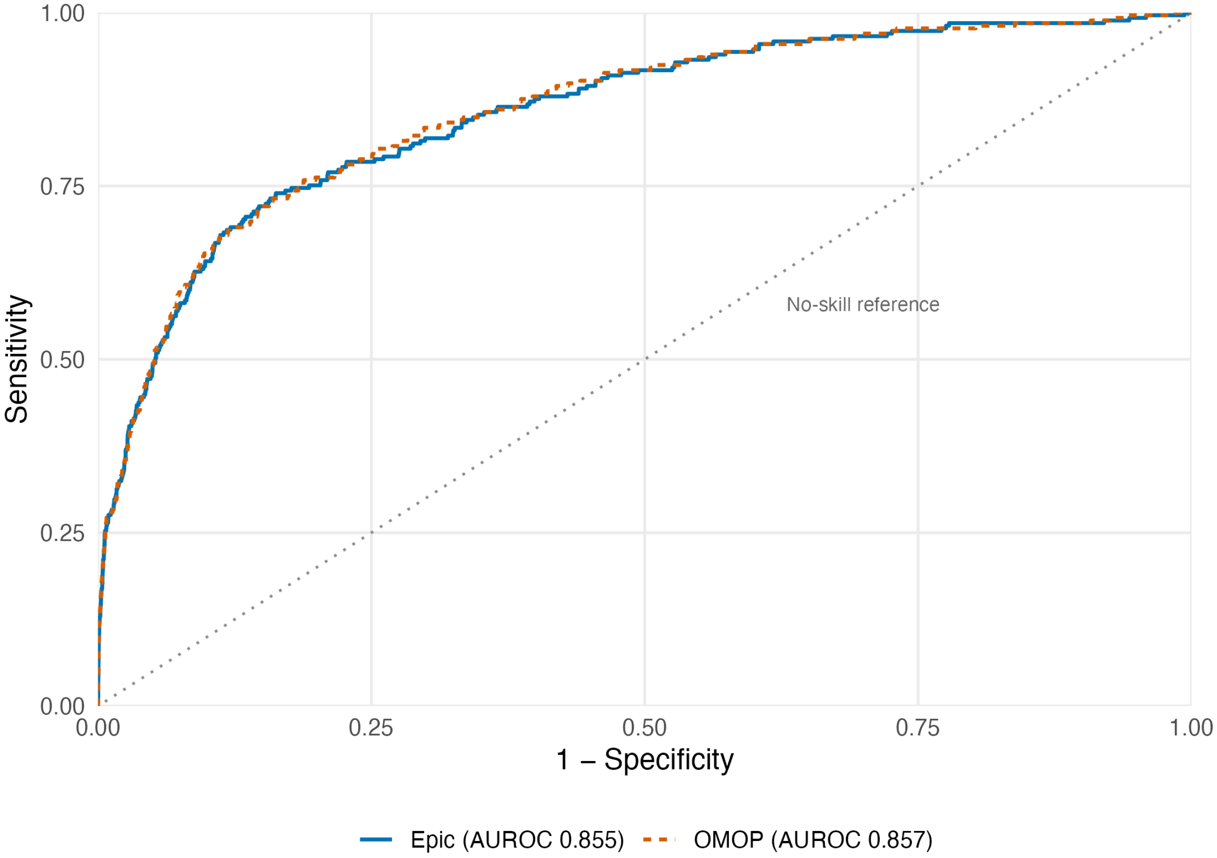



eFigure 2. Apparent ROC curves for the paired-cohort Epic and OMOP models. Each curve shows the trade-off between sensitivity and the false-positive rate across cutoffs. These are apparent curves drawn on the development cohort; Table 2 of the main manuscript reports optimism-corrected AUROC estimates.

### eFigure 3. Apparent Precision–Recall Curves for Epic and OMOP Models

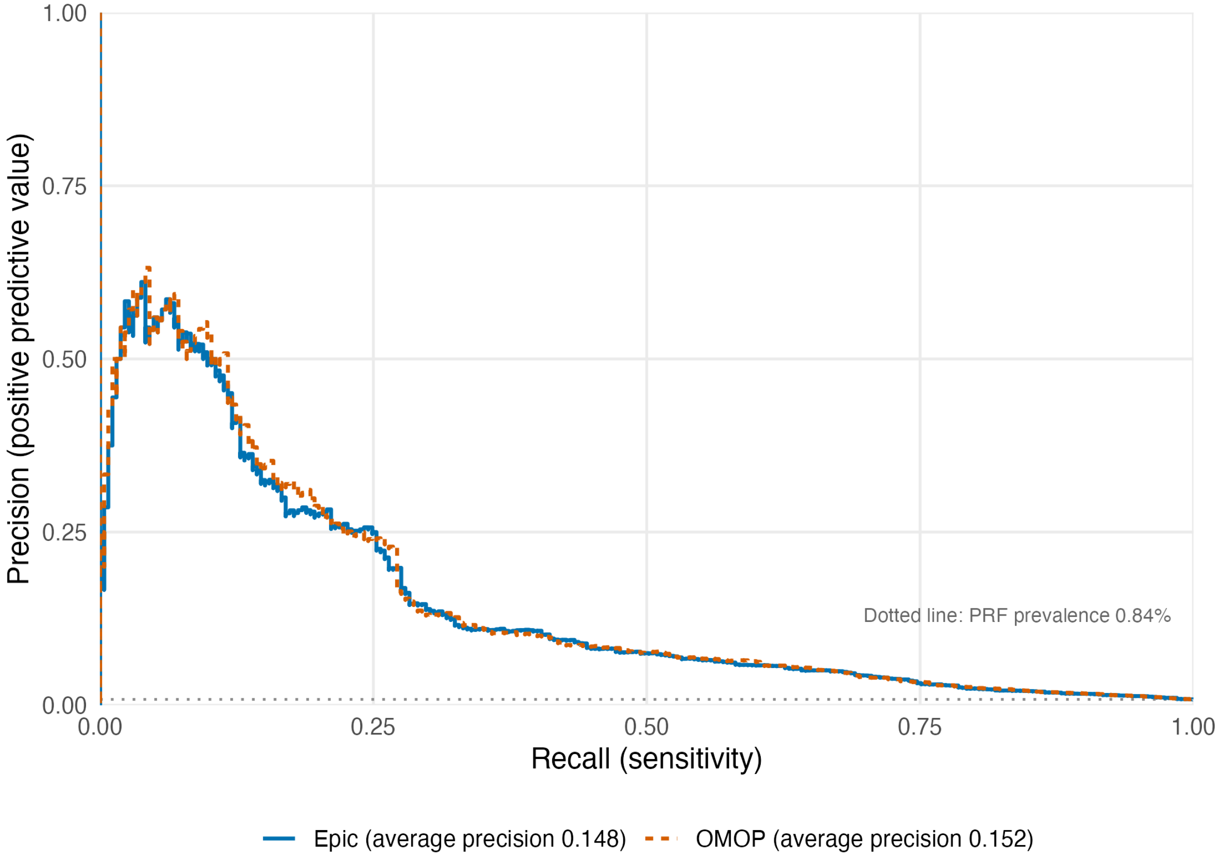


eFigure 3. Apparent precision-recall curves for the paired-cohort models. The dotted line is the observed PRF rate. Precision is the share of flagged encounters that meet the outcome, and recall is the share of all events detected. The curve illustrates the workload trade-off in development data. It does not establish a practical ceiling or performance in a new cohort.

#### eFigure 4. Apparent Calibration of Predicted PRF Risk

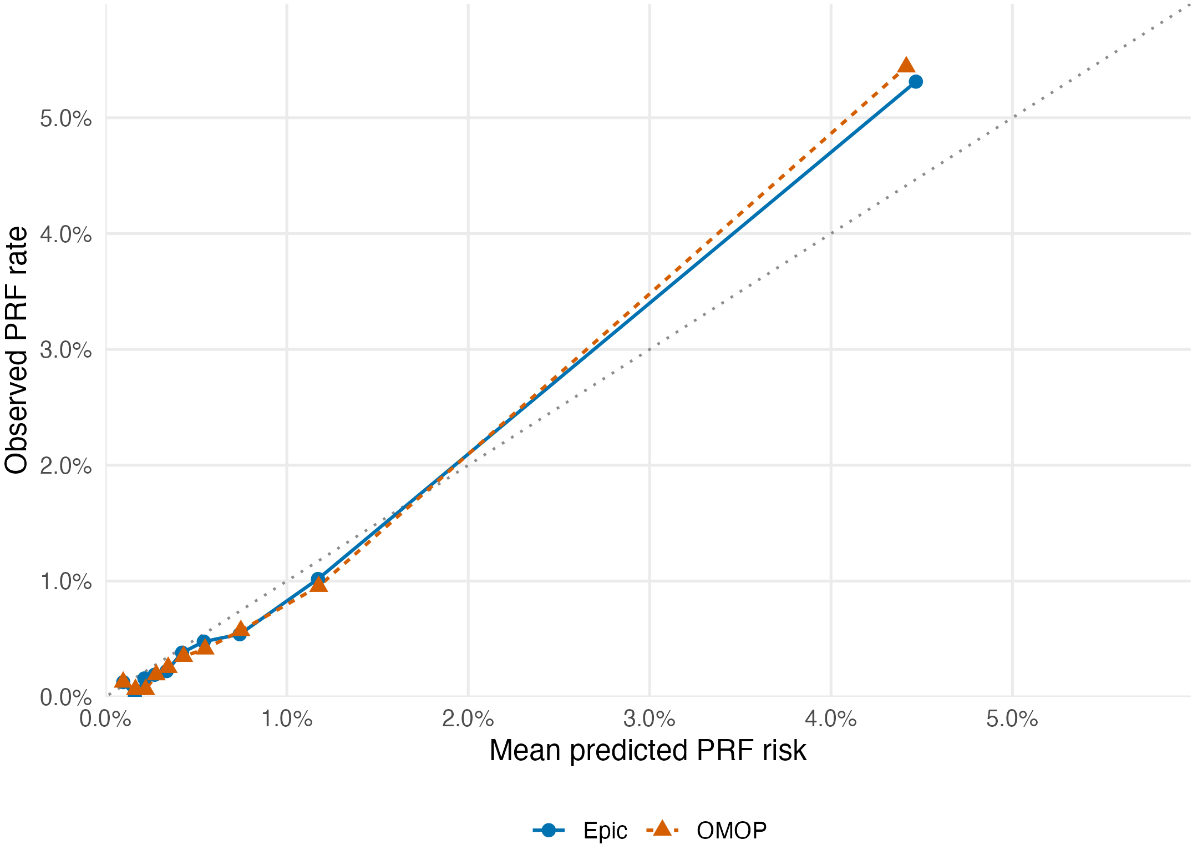


eFigure 4. Apparent decile calibration for the paired-cohort Epic and OMOP models. Encounters are grouped by predicted risk, and each point compares average predicted risk with the observed event rate in that group. Closeness to the diagonal describes apparent grouped calibration; it does not establish individual-risk accuracy or external calibration.

#### eTable 6. Encounter-Level Agreement Between Epic and OMOP Models at a Fixed 10% Hypothetical Alert Rate

| Measure | Result | Interpretation |
| --- | --- | --- |
| Paired population | 31,439 encounters; 265 PRF | Same encounters and |

| | cases | outcome labels |
|---|---|---|
| Each model’s top-10% alert list | 3,144 encounters | Source-specific risk threshold |
| Flagged by both | 2,917 (92.8%; 95% CI 92.2–93.7%) | Patient-cluster bootstrap; fitted models held fixed |
| Flagged only by Epic / OMOP | 227 / 227 | 454 discordant alerts in total |
| PRF cases flagged by both | 165 of 173 flagged by either (95.4%) | Epic flagged 167; OMOP flagged 171 |
| Jaccard / Cohen κ | 0.865 / 0.920 | Agreement between paired-cohort model top-decile lists |
| Spearman rank correlation | 0.972 | Predicted-risk percentile rankings |
| Discordant encounters within the other model's highest-risk 20% | 94.3% of 454 discordant encounters | Most discordant encounters remained relatively highly ranked by both models |
| Same-source vs cross-source refits | 98.3% vs 93.8% median top-decile overlap | 10 stochastic refits per source |

eTable 6. Alert-list agreement was evaluated on 31,439 paired encounters. At a fixed 10% hypothetical alert rate, each model independently flagged its highest-ranked 3,144 encounters. Overlap was calculated as the proportion of one model's flagged encounters also flagged by the other. The 95% confidence interval was estimated using 1,000 patient-cluster bootstrap resamples, with fitted models held fixed and alert thresholds recalculated in each resample. The 94.3% statistic represents the proportion of encounters flagged by only one model that remained at or above the other model's 80th predicted-risk percentile. Same-source and cross-source refit comparisons were descriptive analyses using 10 random-seed refits per source. These findings represent apparent development-sample agreement, not cross-validated or prospectively deployed alerts.

**eTable 7. Apparent development-sample operating characteristics at common targets**

| Target | Source | Sensitivity | Specificity | PPV | Flagged |
| --- | --- | --- | --- | --- | --- |
| 10% flagged | Epic | 63% | 90% | 5.3% | 10.0% |
| 10% flagged | OMOP | 65% | 90% | 5.4% | 10.0% |
| 80% sensitivity | Epic | 80% | 72% | 2.4% | 28.0% |
| 80% sensitivity | OMOP | 80% | 75% | 2.6% | 25.7% |
| 90% sensitivity | Epic | 90% | 54% | 1.7% | 45.9% |
| 90% sensitivity | OMOP | 90% | 56% | 1.7% | 44.5% |

eTable 7. Values represent apparent operating characteristics calculated from development-sample predictions. At fixed alert-rate targets, thresholds were selected to flag the specified proportion of encounters; at fixed sensitivity targets, thresholds were selected to identify the

specified proportion of PRF events. These estimates are descriptive and are not equivalent to out-of-fold operating characteristics. The corresponding cross-validated results are reported separately in Table 3 of the main manuscript.

**eFigure 5. Apparent alert burden and yield at common operating targets**

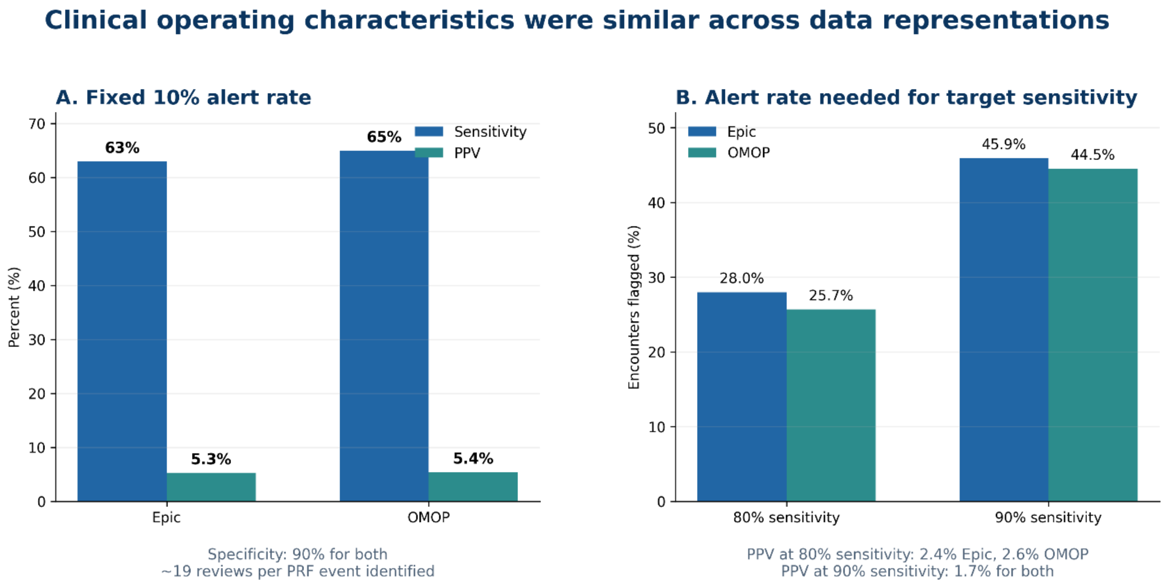



eFigure 5. Panel A compares sensitivity and positive predictive value for Epic and OMOP when each model flags the highest-risk 10% of surgical encounters. Panel B shows the proportion of encounters flagged to achieve 80% and 90% sensitivity. All estimates are based on apparent development-sample predictions and correspond to eTable 7. These thresholds were not prospectively implemented. Repeated out-of-fold operating characteristics are reported separately in Table 3 and Figure 2B of the main manuscript. Apparent operating characteristics should not be interpreted as validated clinical performance.

**eTable 8. Comparison of Apparent and Out-of-Fold Clinical Operating Characteristics**

| Operating | Reported result | Interpretation |
| --- | --- | --- |
| 10% alert rate, out-of-fold | Epic: 61% sensitivity; OMOP: | Five repeats of 10-fold |

| | | |
|---|---|---|
| | 62% sensitivity | patient-grouped cross-validation |
| 90% sensitivity, out-of-fold | Epic: 52.1% flagged; OMOP: 49.3% flagged | NNE: 68 (Epic), 65 (OMOP) |
| 90% sensitivity, apparent | Epic: 45.9% flagged; OMOP: 44.5% flagged | Development-sample estimates; potentially optimistic |

eTable 8. Out-of-fold operating characteristics were estimated using five repeats of 10-fold patient-grouped cross-validation, with imputation and model selection repeated within training folds. Apparent estimates were calculated from development-sample predictions and may underestimate the clinical workload required to achieve a specified sensitivity. NNE (number needed to evaluate) represents the number of encounters flagged per PRF case detected. All operating thresholds were hypothetical and were not prospectively implemented. Apparent and out-of-fold estimates were derived using different evaluation procedures and should not be interpreted interchangeably. Apparent and out-of-fold estimates use the same 31,439 paired encounters and PRF definition; they differ only in whether each encounter was scored by a model fitted to it.

**eTable 9. Discordance among top-decile alert groups**

| Recorded input differs | Both flagged (n=2,917) | One only (n=454) | Neither (n=28,068) |
|---|---|---|---|
| Any input | 197 (6.8%) | 179 (39.4%) | 2,693 (9.6%) |
| Surgical specialty | 90 (3.1%) | 154 (33.9%) | 1,579 (5.6%) |
| Race | 17 (0.6%) | 20 (4.4%) | 146 (0.5%) |
| Ethnicity | 10 (0.3%) | 19 (4.2%) | 104 (0.4%) |

eTable 9. Among encounters flagged by only one model, 39.4% had at least one discordant recorded input, compared with 6.8% of encounters flagged by both models. Surgical-specialty

classifications differed in 33.9% versus 3.1%, respectively. However, 60.6% of discordantly flagged encounters had identical recorded inputs across representations, indicating that observed input differences alone do not explain all alert-list disagreement. Independently estimated model coefficients, stochastic imputation, and other model-fitting variability may also contribute. These descriptive comparisons do not establish that any individual predictor caused discordant classifications.

**eTable 10. Selected sensitivity analyses**

| Analysis | Reported result | Interpretation |
| --- | --- | --- |
| OMOP−Epic AUROC, native specialty | +0.0027 (interval −0.0004 to +0.0159) | Primary 250-resample paired bootstrap; the headline 2,000-resample interval is −0.0006 to +0.0161 |
| OMOP−Epic AUROC, aligned specialty | −0.0015 (−0.0040 to +0.0042) | Source classification affects contrast |
| Native minus aligned difference | +0.0042 (+0.0002 to +0.0159) | Not a causal estimate |
| Full-data vs fold-specific imputation | Epic 0.837 vs 0.837; OMOP 0.847 vs 0.847 | Full source cohorts; one 10-fold split, no interval; does not rule out leakage |
| Epic-only Elixhauser inclusion | AUROC +0.0173 (0.0008 to 0.0327) | Full Epic cohort; corrected AUROC 0.856 with vs 0.839 without; not a paired Epic–OMOP comparison |

eTable 10. The native-specialty and aligned-specialty AUROC contrasts were estimated with the same 250 paired resamples as the primary comparison. The native-specialty interval

(−0.0004 to +0.0159) differs from the headline 2,000-resample paired AUROC interval (−0.0006 to +0.0161) only because the headline interval used 2,000 resamples. For the alignment analysis, OMOP surgical-specialty categories were replaced with the matched Epic categories, which served as the analytic reference. The native-minus-aligned difference describes the sensitivity of the performance contrast to specialty classification and should not be interpreted as a causal effect. All intervals are 95% location-shifted patient-cluster bootstrap intervals from 250 resamples. The aligned contrast and the native-minus-aligned difference were computed replicate by replicate on the same paired resamples, and the Elixhauser difference was paired in the same way within the Epic cohort. The imputation comparison is a single split and has no interval. Elixhauser uses diagnoses present on admission but not coded until discharge; thus, the Elixhauser sensitivity analysis uses information not available at prediction time.
